# Oral Anticoagulant With or Without Antiplatelet Therapy by Cerebrovascular Stenosis: ATIS-NVAF Trial Subgroup Analysis

**DOI:** 10.64898/2026.12.04.26369722

**Authors:** So Sawamura, Manabu Shirakawa, Kazutaka Uchida, Hidetoshi Matsukawa, Shuhei Okazaki, Kanta Tanaka, Yukako Yazawa, Ryosuke Doijiri, Masatoshi Koga, Masafumi Ihara, Shiro Yamamoto, Takeshi Yoshimoto, Haruko Yamamoto, Teruyuki Hirano, Kazunori Toyoda, Nobuyuki Sakai, Shinichi Yoshimura, Hiroshi Yamagami

## Abstract

**Background:** In patients with ischemic stroke, nonvalvular atrial fibrillation, and atherosclerotic cardiovascular disease, the presence of carotid or intracranial artery stenosis may suggest a role for adding antiplatelet therapy to oral anticoagulants (OACs). We examined whether cerebrovascular stenosis (CVS) modifies the effect of combination therapy compared with OAC monotherapy.

**Methods:** The 316 patients from the Antithrombotic Therapy in Ischemic Stroke Patients with Nonvalvular Atrial Fibrillation and Atherothrombosis (ATIS-NVAF) trial were stratified by CVS status (+, n = 162; −, n = 154). Outcomes within each stratum were compared between combination therapy (OACs plus antiplatelet agents) and OAC monotherapy. The primary outcome was recurrent ischemic stroke; secondary outcomes included major and clinically relevant nonmajor bleeding, intracranial hemorrhage, and all-cause mortality.

**Results:** In the CVS (+) stratum, combination therapy was not associated with a reduction in recurrent ischemic stroke (adjusted hazard ratio [HR], 1.04; 95% confidence interval [CI], 0.39–2.78; P = 0.94) but was associated with an increased bleeding risk (adjusted HR, 3.82; 95% CI, 1.37–10.6; P = 0.01). In the CVS (−) stratum, no significant difference was observed in stroke recurrence (adjusted HR, 0.42; 95% CI, 0.13–1.41; P = 0.16) or bleeding (adjusted HR, 1.61; 95% CI, 0.64–4.05; P = 0.31). No significant interaction was detected between CVS status and treatment effect for either outcome (P for interaction = 0.27 for both). The number of intracranial hemorrhage events was small in both strata. All-cause mortality did not differ between the treatment groups within each stratum.

**Conclusions:** In this prespecified subgroup analysis of the ATIS-NVAF trial, CVS did not significantly modify the effect of combination therapy on recurrent ischemic stroke or bleeding. These findings do not support the routine addition of antiplatelet therapy to OAC on the basis of CVS alone.

## Introduction

Nonvalvular atrial fibrillation (NVAF) is a major cause of ischemic stroke, and oral anticoagulants (OACs) remain the cornerstone of secondary prevention.^1–7^ Nevertheless, recurrent ischemic stroke can occur despite adequate OAC treatment, suggesting involvement of other mechanisms. Recent observational studies have suggested that ischemic stroke in patients with NVAF does not always have a cardioembolic origin and may involve competing mechanisms, including atherothrombotic processes.^8,9^ Some patients with NVAF have concomitant atherosclerotic cardiovascular disease (ASCVD), and ischemic stroke in this population may have non-cardioembolic origins.^2,10^ These patients have a relatively high risk of recurrent stroke, as atherosclerotic disease is a risk factor for recurrence.^9^ Although NVAF strongly indicates treatment with OACs, the index stroke mechanism may appear atherothrombotic. Consequently, physicians often add antiplatelet agents to OAC therapy, particularly during the acute phase, despite the increased bleeding risk and uncertain net benefits.

Randomized trials in patients with NVAF undergoing percutaneous coronary intervention have demonstrated that combination therapy with antiplatelets and OACs increases bleeding, without a clear anti-ischemic benefit.^11–14^ However, evidence specific to ischemic stroke is scarce, especially regarding the modification of treatment effects by underlying atherosclerotic components such as cerebrovascular stenosis. The Antithrombotic Therapy in Ischemic Stroke Patients with Nonvalvular Atrial Fibrillation and Atherothrombosis (ATIS-NVAF) trial was a randomized study that enrolled patients with NVAF and concomitant ASCVD (carotid or intracranial artery stenosis, atherothrombotic or lacunar stroke, ischemic heart disease, or peripheral artery disease) who had experienced ischemic stroke or transient ischemic attack. In this trial, combination therapy provided no net clinical benefit over OAC monotherapy and was associated with a higher risk of bleeding.^15^ Although cerebrovascular stenosis (CVS), including carotid and intracranial artery stenosis, may increase the risk of recurrent ischemic stroke, whether CVS modifies the comparative effectiveness and safety of these antithrombotic strategies has not been evaluated in detail. In the main trial, the treatment effect on the composite primary outcome did not differ significantly according to the presence of carotid or intracranial artery stenosis (P for interaction = 0.13); however, stroke-specific and bleeding outcomes in each stratum have not been reported. ^15^

In the present study, we conducted a prespecified subgroup analysis of the ATIS-NVAF trial to examine whether CVS status modifies the effect of combination therapy compared with OAC monotherapy on recurrent ischemic stroke, bleeding events, intracranial hemorrhage, and all-cause mortality.

## Methods

### Data Availability

The data that support the findings of this study are available from the corresponding author upon reasonable request.

### Study design

This study was a prespecified subgroup analysis of the ATIS-NVAF trial, focusing on treatment effects according to the presence or absence of carotid or intracranial artery stenosis. The ATIS-NVAF trial was a multicenter, open-label, randomized controlled trial conducted at 41 centers in Japan. The trial enrolled 316 patients with NVAF and concomitant ASCVD who experienced ischemic stroke or transient ischemic attack 8–360 days before enrollment. The patients were randomly assigned at a 1:1 ratio to receive OAC monotherapy or combination therapy with OACs and antiplatelet agents. Detailed trial design and primary results have been reported previously.^15^ The ATIS-NVAF trial was funded by Bristol Myers Squibb and Pfizer. This study was approved by the Institutional Review Board of Hyogo Medical University (approval number: 5215). Individual written informed consent was waived, and participants were given the opportunity to opt out via publicly disclosed study information.

### Patient stratification

Patients were classified based on whether they had CVS, defined according to the criteria of the main ATIS-NVAF trial as carotid artery stenosis (≥50% diameter stenosis, symptomatic or asymptomatic, or a history of carotid artery stenting or endarterectomy) or intracranial artery stenosis (≥50% diameter stenosis of a major intracranial artery [intracranial internal carotid, anterior cerebral (A1–A2), middle cerebral (M1–M2), posterior cerebral (P1–P2), vertebral, or basilar artery], or a history of intracranial stenting or bypass surgery).^15^ Patients with either or both were assigned to the CVS (+) stratum and the remainder to the CVS (−) stratum. Within each stratum, the outcomes were compared between patients receiving OAC monotherapy and those receiving combination therapy with OACs and antiplatelet agents.

### Outcomes

CVS status was prespecified as a subgroup variable in the statistical analysis plan of the ATIS-NVAF trial. Given that cerebrovascular stenosis was hypothesized to increase the risk of atherothrombotic stroke recurrence, recurrent ischemic stroke was designated as the primary outcome in this subgroup analysis, although the primary outcome of the main trial was a composite outcome. The composite outcome of the main trial was designed to weigh the overall benefits and risks of combination therapy, whereas this analysis tested the more specific hypothesis that CVS modifies the effect of antiplatelet therapy on stroke recurrence, an effect that could be diluted in a composite outcome. The statistical analysis plan also specified that subgroup analyses, including tests for treatment-by-subgroup interaction, be performed for both the primary and secondary outcomes of the main trial. Secondary outcomes included bleeding events, intracranial hemorrhage, and all-cause mortality. Because this analysis focused on cerebrovascular events, intracranial hemorrhage was also assessed as a separate outcome, in addition to its inclusion in overall bleeding events. Bleeding events were defined as major bleeding and clinically relevant nonmajor bleeding according to the criteria of the International Society on Thrombosis and Hemostasis.^16,17^ Intracranial hemorrhage included symptomatic subarachnoid, subdural, epidural, or intracerebral hemorrhage diagnosed by head computed tomography or magnetic resonance imaging. Microbleeds identified on T2*-weighted magnetic resonance imaging were excluded. Recurrent ischemic stroke, bleeding events, intracranial hemorrhage, and all-cause mortality were prespecified outcomes in the main ATIS-NVAF trial.^15^ All clinical events were adjudicated by a blinded independent central review committee. As antiplatelet therapy is not routinely introduced in clinical practice when the qualifying ASCVD condition is limited to asymptomatic carotid and/or intracranial artery stenosis, we performed a post hoc sensitivity analysis by excluding these patients from the analysis.^18,19^ Patients with a history of atherothrombotic or lacunar (perforating artery) stroke, ischemic heart disease, or peripheral artery disease were retained even if asymptomatic stenosis was also present.

### Statistical analysis

Data are presented as median (interquartile range [IQR]) or number (%). The treatment groups were compared using the Wilcoxon rank-sum test for continuous variables and the χ^2^ test or Fisher’s exact test, as appropriate, for categorical variables. Primary and secondary outcomes were evaluated separately within the CVS (+) and CVS (−) strata. The cumulative incidence of recurrent ischemic stroke and bleeding events was estimated using the Kaplan–Meier method and compared between the treatment groups using the log-rank test within each stratum. Hazard ratios (HRs) with 95% confidence intervals (CIs) were estimated using Cox proportional hazards models adjusted for the CHADS_2_ score^20^ and sex. Given the limited number of events in each stratum, the number of covariates was restricted to two to avoid overfitting; the CHADS_2_ score was selected because it summarizes major baseline risk factors for stroke, including age, and sex was selected because it was one of the minimization factors for treatment allocation in the main trial. Although the statistical analysis plan of the main trial specified unadjusted Cox models, adjusted models were used as the primary analysis in this subgroup analysis because randomization does not ensure balance in baseline characteristics within subgroups; unadjusted HRs are also reported. The CHADS_2_ score was entered as an ordinal variable. Efficacy outcomes were analyzed in the intention-to-treat population, and safety outcomes were analyzed in the safety analysis set, which included all patients who received at least one dose of the assigned treatment. Owing to the treatment crossover in the main trial, the composition of the safety analysis set may differ slightly from that of the intention-to-treat population within each stratum. To assess whether the treatment effect differed according to CVS status, the interaction terms between the treatment strategy and CVS status were included in the Cox proportional hazards model. Missing baseline characteristic data were not imputed and were excluded from the corresponding analyses. All tests were two-sided, and *P* < 0.05 was considered statistically significant. Statistical analyses were performed using JMP software (version 18.0; SAS Institute Inc., Cary, NC, USA). This study followed the Consolidated Standards of Reporting Trials (CONSORT) reporting guidelines.

## Results

### Study population

Of the 316 patients enrolled in the ATIS-NVAF trial, 162 were classified into the CVS (+) stratum and 154 into the CVS (−) stratum. In the CVS (+) stratum, 77 patients (47.5%) were assigned to combination therapy and 85 (52.5%) to OAC monotherapy. In the CVS (−) stratum, 82 patients (53.2%) were assigned to combination therapy and 72 (46.8%) to OAC monotherapy (Figure 1).

**Figure 1.**
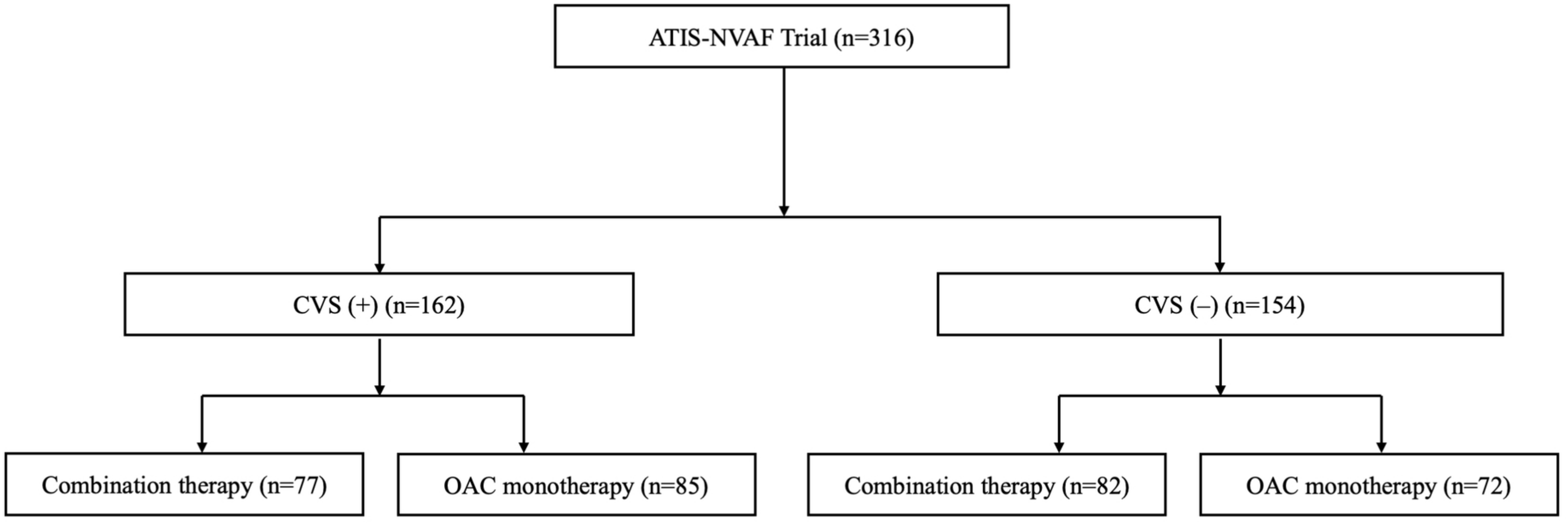
Study flow chart and patient stratification. CVS, cerebrovascular stenosis; OAC, oral anticoagulant

### Baseline characteristics

The median age was higher in the CVS (+) stratum than in the CVS (−) stratum (79 [IQR, 73–84] vs. 76 [IQR, 70–82] years), whereas the proportion of female patients was similar between the strata (27.8% vs. 29.2%). Within the CVS (+) stratum, carotid artery stenosis was present in 42.6% of the patients, intracranial artery stenosis in 63.6%, and both in 6.2%. The proportions of patients with ischemic heart disease (9.3% vs. 25.3%; *P* = 0.0001), myocardial infarction (2.5% vs. 9.7%; *P* = 0.007), and percutaneous coronary intervention (3.1% vs. 9.7%; *P* = 0.02) were significantly lower in the CVS (+) stratum. Among the direct oral anticoagulants, apixaban was the most frequently used agent in both strata (42.0% and 42.2%), followed by edoxaban (29.6% and 27.3%), rivaroxaban (13.6% and 18.2%), and dabigatran (8.0% and 6.5%), with no significant difference between the strata. The other baseline demographic and clinical characteristics were generally balanced between the two strata (Table 1). Within each stratum, most baseline characteristics were comparable between the combination and OAC monotherapy groups, with some exceptions: in the CVS (+) stratum, intracranial artery stenosis (55.8% vs. 70.6%) and ischemic heart disease (3.9% vs. 14.1%) were less frequent in the combination therapy group than in the OAC monotherapy group (Table 2).

**Table 1.** Baseline Characteristics.

| **Variable<br>(Carotid or intracranial artery stenosis)** | **CVS (+)<br>n = 162** | **CVS (–)<br>n = 154** | ***P* value** |
|---|---|---|---|
| **Baseline characteristics** |  |  |  |
| Age, y (median, IQR) | 79 (73–84) | 76 (70–82) | 0.002 |
| Female sex | 45 (27.8) | 45 (29.2) | 0.78 |
| Smoking | 78 (48.2) | 75 (49.3) | 0.83 |
| Current smoking | 14 (8.6) | 23 (14.9) |  |
| Past smoking | 64 (39.5) | 52 (33.8) |  |
| modified Rankin Scale |  |  | 0.82 |
| 0 | 34 (21.0) | 35 (22.7) |  |
| 1 | 46 (28.4) | 42 (27.3) |  |
| 2 | 34 (21.0) | 26 (16.9) |  |
| 3 | 33 (20.4) | 32 (20.8) |  |
| 4 | 15 (9.3) | 19 (12.3) |  |
| **Past medical history** |  |  |  |
| Hypertension | 145 (89.5) | 135 (88.2) | 0.72 |
| Dyslipidemia | 119 (73.5) | 102 (66.7) | 0.19 |
| Diabetes mellitus | 52 (32.1) | 44 (28.8) | 0.52 |
| Carotid artery stenosis | 69 (42.6) | 0 | < 0.001 |
| Symptomatic | 22 (13.6) | 0 |  |
| Asymptomatic | 38 (23.5) | 0 |  |
| Unknown | 9 (5.6) | 0 |  |
| Intracranial artery stenosis | 103 (63.6) | 0 | < 0.001 |
| Symptomatic | 50 (30.9) | 0 |  |
| Asymptomatic | 51 (31.5) | 0 |  |
| Unknown | 2 (1.2) | 0 |  |
| Carotid and intracranial artery stenosis | 10 (6.2) | 0 | < 0.001 |
| Ischemic heart disease | 15 (9.3) | 39 (25.3) | 0.0001 |
| Myocardial infarction | 4 (2.5) | 15 (9.7) | 0.007 |
| Angina pectoris | 8 (4.9) | 14 (9.1) | 0.15 |
| Coronary artery bypass | 2 (1.2) | 2 (1.3) | 1 |
| Percutaneous Coronary Intervention | 5 (3.1) | 15 (9.7) | 0.02 |
| Previous cerebral infarction | 61 (37.7) | 45 (29.2) | 0.11 |
| **Medicine** |  |  |  |
| Antihypertensive agents | 138 (85.2) | 123 (80.4) | 0.26 |
| Lipid-lowering agents | 110 (67.9) | 95 (62.1) | 0.28 |
| Statin | 106 (65.4) | 90 (58.8) | 0.23 |
| Antidiabetic agents | 46 (28.4) | 36 (23.5) | 0.33 |
| Warfarin | 11 (6.8) | 8 (5.2) | 0.56 |
| Direct oral anticoagulant |  |  |  |
| Dabigatran | 13 (8.0) | 10 (6.5) | 0.60 |
| Rivaroxaban | 22 (13.6) | 28 (18.2) | 0.26 |
| Apixaban | 68 (42.0) | 65 (42.2) | 0.97 |
| Edoxaban | 48 (29.6) | 42 (27.3) | 0.64 |
| Antiplatelet agents |  |  |  |
| Aspirin | 40 (24.7) | 42 (27.3) | 0.60 |
| Clopidogrel | 22 (13.6) | 27 (17.5) | 0.33 |
| Prasugrel | 0 | 0 |  |
| Ticlopidine | 0 | 0 |  |
| Cilostazol | 14 (8.6) | 13 (8.4) | 0.95 |
| **Scoring** |  |  |  |
| CHADS2 score |  |  | 0.24 |
| 2 | 4 (2.5) | 5 (3.3) |  |
| 3 | 35 (21.6) | 45 (29.4) |  |
| 4 | 83 (51.2) | 79 (51.6) |  |
| 5 | 37 (22.8) | 23 (15.0) |  |
| 6 | 3 (1.9) | 1 (0.7) |  |

※One patient in the CVS (−) group had extensive missing baseline data and was excluded from the safety analysis; percentages for affected variables were calculated using the number of patients with available data.
Combination, oral anticoagulant and antiplatelet combination therapy; DOAC, direct oral anticoagulant; Mono, oral anticoagulant monotherapy; mRS, modified Rankin Scale; IQR, interquartile range. Data expressed as number of cases (%), unless otherwise indicated.

**Table 2.** Baseline Characteristics According to Carotid or Intracranial Artery Stenosis and Antithrombotic Strategy.

| **Variable<br>(Carotid or intracranial artery stenosis)** | **CVS (+)<br>n = 162** |  | **CVS (–)<br>n = 154** |  |
|  | **Combination<br>n = 77** | **Mono<br>n = 85** | **Combination<br>n = 82** | **Mono<br>n = 72** |
|---|---|---|---|---|
| **Baseline characteristics** |  |  |  |  |
| Age, y (median, IQR) | 78 (73–83) | 79 (75–84) | 76.5 (70–82) | 76 (70–81) |
| Female sex | 22 (28.6) | 23 (27.1) | 24 (29.3) | 21 (29.2) |
| Smoking | 39 (50.7) | 39 (45.9) | 36 (43.9) | 39 (55.7) |
| Current smoking | 8 (10.4) | 6 (7.1) | 11 (13.4) | 12 (16.7) |
| Past smoking | 31 (40.3) | 33 (38.8) | 25 (30.5) | 27 (37.5) |
| modified Rankin Scale |  |  |  |  |
| 0 | 17 (22.1) | 17 (20.0) | 17 (20.7) | 18 (25.0) |
| 1 | 22 (28.6) | 24 (28.2) | 25 (30.5) | 17 (23.6) |
| 2 | 15 (19.5) | 19 (22.4) | 13 (15.9) | 13 (18.1) |
| 3 | 19 (24.7) | 14 (16.5) | 18 (22.0) | 14 (19.4) |
| 4 | 4 (5.2) | 11 (12.9) | 9 (11.0) | 10 (13.9) |
| **Past medical history** |  |  |  |  |
| Hypertension | 68 (88.3) | 77 (90.6) | 72 (87.8) | 63 (88.7) |
| Dyslipidemia | 59 (76.6) | 60 (70.6) | 57 (69.5) | 45 (63.4) |
| Diabetes mellitus | 27 (35.1) | 25 (29.4) | 22 (26.8) | 22 (31.0) |
| Carotid artery stenosis | 36 (46.8) | 33 (38.8) | 0 | 0 |
| Symptomatic | 13 (16.9) | 9 (10.6) | 0 | 0 |
| Asymptomatic | 18 (23.4) | 20 (23.5) | 0 | 0 |
| Unknown | 5 (6.5) | 4 (4.7) | 0 | 0 |
| Intracranial artery stenosis | 43 (55.8) | 60 (70.6) | 0 | 0 |
| Symptomatic | 22 (28.6) | 28 (32.9) | 0 | 0 |
| Asymptomatic | 19 (24.7) | 32 (37.6) | 0 | 0 |
| Unknown | 2 (2.6) | 0 | 0 | 0 |
| Carotid and intracranial artery stenosis | 2 (2.6) | 8 (9.4) | 0 | 0 |
| Ischemic heart disease | 3 (3.9) | 12 (14.1) | 23 (28.1) | 16 (22.2) |
| Myocardial infarction | 0 | 4 (4.7) | 9 (11.0) | 6 (8.3) |
| Angina pectoris | 2 (2.6) | 6 (7.1) | 8 (9.8) | 6 (8.3) |
| Coronary artery bypass | 0 | 2 (2.4) | 2 (2.4) | 0 |
| Percutaneous Coronary Intervention | 0 | 5 (5.9) | 6 (7.3) | 9 (12.5) |
| Previous cerebral infarction | 30 (39.0) | 31 (36.5) | 24 (29.3) | 21 (29.2) |
| **Medicine** |  |  |  |  |
| Antihypertensive agents | 65 (84.4) | 73 (85.9) | 66 (80.5) | 57 (80.3) |
| Lipid-lowering agents | 55 (71.4) | 55 (64.7) | 54 (65.9) | 41 (57.8) |
| Statin | 52 (67.5) | 54 (63.5) | 52 (63.4) | 38 (53.5) |
| Antidiabetic agents | 24 (31.2) | 22 (25.9) | 16 (19.5) | 20 (28.2) |
| Warfarin | 4 (5.2) | 7 (8.2) | 6 (7.3) | 2 (2.8) |
| Direct oral anticoagulant |  |  |  |  |
| Dabigatran | 8 (10.4) | 5 (5.9) | 1 (1.2) | 9 (12.5) |
| Rivaroxaban | 8 (10.4) | 14 (16.5) | 15 (18.3) | 13 (18.1) |
| Apixaban | 30 (39.0) | 38 (44.7) | 31 (37.8) | 34 (47.2) |
| Edoxaban | 27 (35.1) | 21 (24.7) | 29 (35.4) | 13 (18.1) |
| Antiplatelet agents |  |  |  |  |
| Aspirin | 40 (52.0) | 0 | 42 (51.2) | 0 |
| Clopidogrel | 22 (28.6) | 0 | 27 (32.9) | 0 |
| Prasugrel | 0 | 0 | 0 | 0 |
| Ticlopidine | 0 | 0 | 0 | 0 |
| Cilostazol | 14 (18.2) | 0 | 13 (15.9) | 0 |
| **Scoring** |  |  |  |  |
| CHADS2 score |  |  |  |  |
| 2 | 2 (2.6) | 2 (2.4) | 2 (2.4) | 3 (4.2) |
| 3 | 17 (22.1) | 18 (21.2) | 26 (31.7) | 19 (26.8) |
| 4 | 42 (54.6) | 41 (48.2) | 42 (51.2) | 37 (52.1) |
| 5 | 14 (18.2) | 23 (27.1) | 12 (14.6) | 11 (15.5) |
| 6 | 2 (2.6) | 1 (1.2) | 0 | 1 (1.4) |

Combination, oral anticoagulant and antiplatelet combination therapy; DOAC, direct oral anticoagulant; Mono, oral anticoagulant monotherapy; mRS, modified Rankin Scale; IQR, interquartile range. Data expressed as number of cases (%), unless otherwise indicated.

### Primary outcome

The 2-year cumulative incidence of recurrent ischemic stroke in the CVS (+) stratum was 13.9% (95% CI, 6.8%–26.4%) in the combination therapy group and 13.0% (95% CI, 6.7%–23.5%) in the OAC monotherapy group (adjusted HR, 1.04; 95% CI, 0.39–2.78; *P* = 0.94). In the CVS (−) stratum, the corresponding incidences were 5.3% (95% CI, 2.0%–13.2%) and 13.1% (95% CI, 6.9%–23.3%), respectively (adjusted HR, 0.42; 95% CI, 0.13–1.41; *P* = 0.16). No significant interaction was detected between CVS status and treatment strategy (*P* for interaction = 0.27). Kaplan–Meier curves demonstrated no significant separation between the treatment groups in either stratum (log-rank *P* = 0.92, CVS [+] stratum; *P* = 0.10, CVS [−] stratum) (Figure 2A and 2B). Kaplan–Meier curves of recurrent ischemic stroke in the CVS (+) stratum, excluding patients whose only qualifying ASCVD condition was asymptomatic carotid or intracranial artery stenosis, showed no significant difference between the treatment groups (log-rank *P* = 0.56) (Figure 3A).

**Figure 2.**
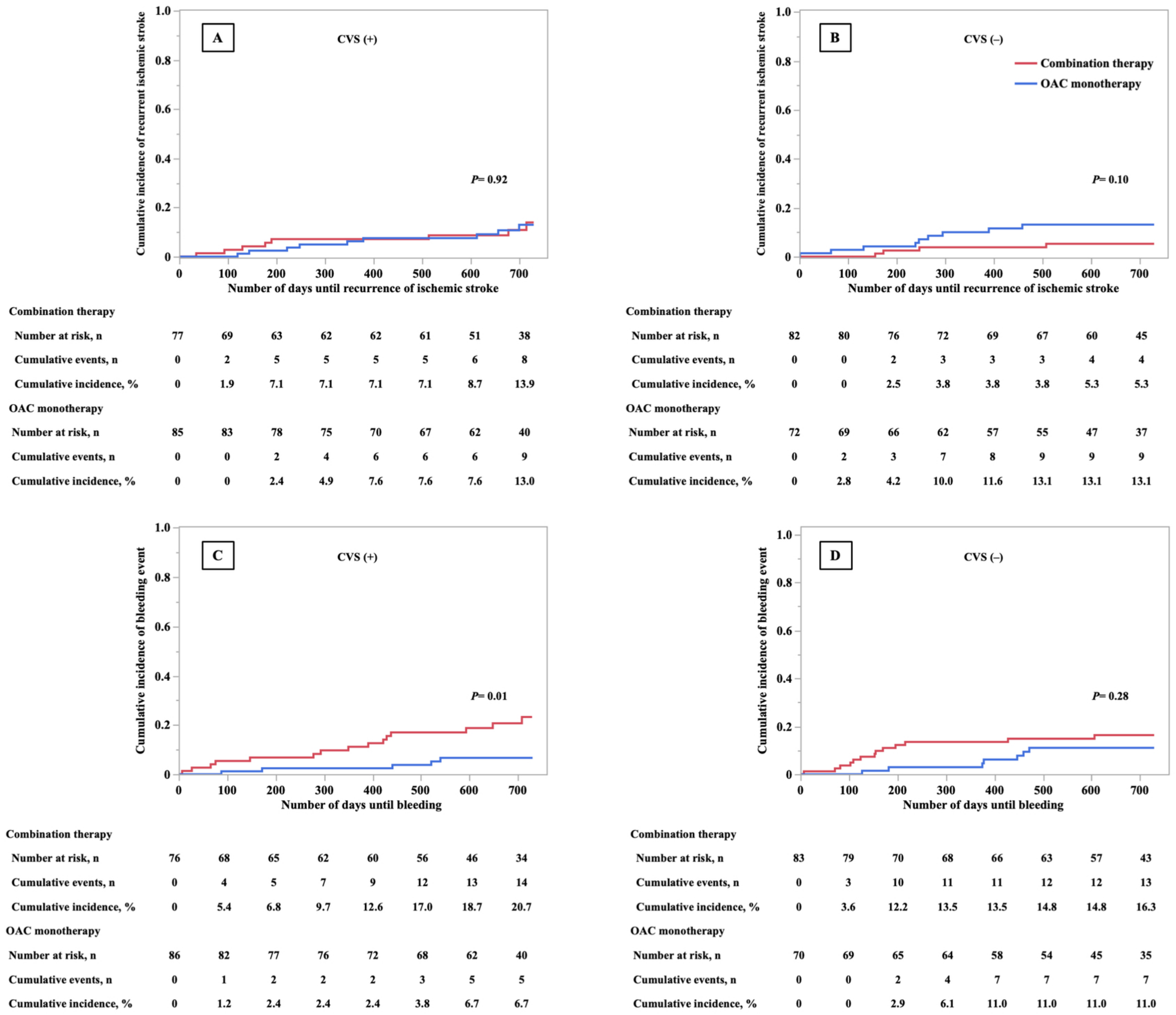
Efficacy and safety outcomes according to cerebrovascular stenosis status. Kaplan–Meier curves comparing combination therapy and OAC monotherapy for recurrent ischemic stroke and bleeding events. (A) Recurrent ischemic stroke in the CVS (+) stratum. (B) Recurrent ischemic stroke in the CVS (−) stratum. (C) Bleeding events in the CVS (+) stratum. (D) Bleeding events in the CVS (−) stratum. *P* values were calculated using the log-rank test. CVS, cerebrovascular stenosis; OAC, oral anticoagulant.

**Figure 3.**
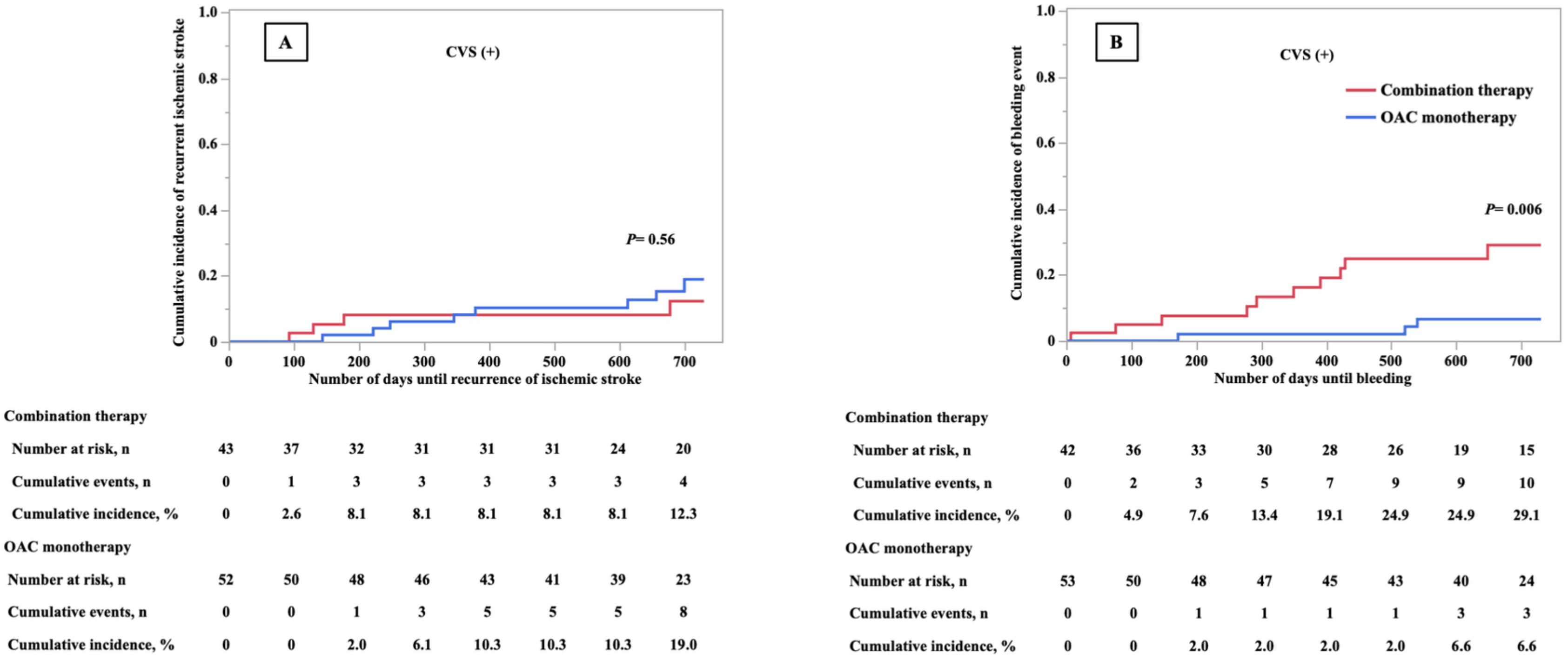
Efficacy and safety outcomes excluding patients with asymptomatic carotid or intracranial artery stenosis. Kaplan–Meier curves of recurrent ischemic stroke and bleeding events in the CVS (+) stratum in the sensitivity analysis excluding patients whose only qualifying ASCVD condition was asymptomatic carotid or intracranial artery stenosis. (A) Recurrent ischemic stroke. (B) Bleeding. *P* values were calculated using the log-rank test. CVS, cerebrovascular stenosis; OAC, oral anticoagulant; ASCVD, atherosclerotic cardiovascular disease.

### Secondary outcomes

The 2-year cumulative incidence of bleeding events in the CVS (+) stratum was 23.2% (95% CI, 14.3%–35.5%) in the combination therapy group and 6.7% (95% CI, 2.8%–15.1%) in the OAC monotherapy group (adjusted HR, 3.82; 95% CI, 1.37–10.6; *P* = 0.01). In the CVS (−) stratum, the corresponding incidences were 16.3% (95% CI, 9.7%–26.1%) and 11.0% (95% CI, 5.3%–21.4%), respectively (adjusted HR, 1.61; 95% CI, 0.64–4.05; *P* = 0.31). No significant interaction was detected between CVS status and treatment strategy for bleeding events (*P* for interaction = 0.27). Kaplan–Meier curves showed significant separation in the CVS (+) stratum (log-rank *P* = 0.01), whereas the difference did not reach statistical significance in the CVS (−) stratum (log-rank *P* = 0.28) (Figure 2C and 2D). The number of intracranial hemorrhage events was small in both strata (combination therapy vs. OAC monotherapy: CVS [+], 2 [3.9%] vs. 1 [1.2%]; CVS [−], 5 [6.2%] vs. 4 [6.9%]), with no significant difference between the treatment groups. All-cause mortality did not differ significantly between the treatment groups in either stratum (CVS [+]: *P* = 0.66; CVS [−]: *P* = 0.71) (Table 3). Kaplan–Meier curves of bleeding events in the CVS (+) stratum, excluding patients whose only qualifying ASCVD condition was asymptomatic carotid or intracranial artery stenosis, showed a significant separation between the treatment groups (log-rank *P* = 0.006) (Figure 3B).

**Table 3.** Primary and Secondary Outcomes.

|  | **CVS (+)** |  |  |  |  |  |  |  | **CVS (–)** |  |  |  |  |  |  |  | **Interaction** |
|  |  | **Cumulative** |  | **Cumulative** | **Crude HR** |  | **Adjusted HR\*** |  |  | **Cumulative** |  | **Cumulative** | **Crude HR** |  | **Adjusted HR\*** |  | ***P* value** |
|  | **No.** | **rate (95% CI),%** | **No.** | **rate (95% CI),%** | **95% CI** | ***P* value** | **95% CI** | ***P* value** | **No.** | **rate (95% CI),%** | **No.** | **rate (95% CI),%** | **95% CI** | ***P* value** | **95% CI** | ***P* value** |  |
|---|---|---|---|---|---|---|---|---|---|---|---|---|---|---|---|---|---|
| **Primary (ITT analysis)** | **Combination (n = 77)** |  | **Mono (n = 85)<sup>†</sup>** |  |  |  |  |  | **Combination (n = 82)** |  | **Mono (n = 72)<sup>‡</sup>** |  |  |  |  |  |  |
| Recurrent ischemic stroke | 8 | 13.9% (6.8–26.4) | 9 | 13.0% (6.7–23.5) | 1.05 (0.41–2.72) | 0.92 | 1.04 (0.39–2.78) | 0.94 | 4 | 5.3% (2.0–13.2) | 9 | 13.1% (6.9–23.3) | 0.38 (0.12–1.24) | 0.11 | 0.42 (0.13–1.41) | 0.16 | 0.27 |
| **Secondary (Safety analysis)** | **n=76** |  | **n=86** |  |  |  |  |  | **n=83** |  | **n=70** |  |  |  |  |  |  |
| Intracranial hemorrhage | 2 | 3.9% (0.9–15.1) | 1 | 1.2% (0.2–8.0) | 2.19 (0.20–24.2) | 0.52 | 2.59 (0.23–29.0) | 0.44 | 5 | 6.2% (2.6–14.1) | 4 | 6.9% (2.6–17.1) | 1.09 (0.29–4.05) | 0.90 | 1.09 (0.29–4.07) | 0.90 | 0.59 |
| Bleeding | 15 | 23.2% (14.3–35.5) | 5 | 6.7% (2.8–15.1) | 3.64 (1.32–10.0) | 0.01 | 3.82 (1.37–10.6) | 0.01 | 13 | 16.3% (9.7–26.1) | 7 | 11.0% (5.3–21.4) | 1.65 (0.66–4.14) | 0.28 | 1.61 (0.64–4.05) | 0.31 | 0.27 |
| All-cause mortality | 3 | 4.7% (1.5–13.7) | 5 | 6.3% (2.6–14.3) | 0.69 (0.16–2.89) | 0.61 | 0.72 (0.17–3.07) | 0.66 | 5 | 6.3% (2.7–14.3) | 5 | 8.7% (3.6–19.5) | 0.85 (0.25–2.95) | 0.80 | 0.79 (0.23–2.74) | 0.71 | 0.85 |

\*Adjusted for CHADS2 score and sex
†One combination-assigned patient crossed over to monotherapy.
‡One monotherapy-assigned patient crossed over to combination therapy, and another withdrew before treatment and was excluded from the safety analysis.
CI, confidence interval; Combination, oral anticoagulant and antiplatelet combination therapy; HR, hazard ratio; ITT, intention to treat; Mono, oral anticoagulant monotherapy.
Data expressed as number of cases (%), unless otherwise indicated.

## Discussion

In this prespecified subgroup analysis of the ATIS-NVAF trial, recurrent ischemic stroke did not differ significantly between combination therapy and OAC monotherapy, irrespective of CVS status. Combination therapy was associated with a higher risk of bleeding in the CVS (+) stratum, with a directionally similar but nonsignificant increase in the CVS (−) stratum. No significant interaction was observed between CVS status and treatment strategy for either outcome, suggesting that CVS status did not identify a subgroup that derived benefit from combination therapy.

Prior reports have indicated that patients with carotid or intracranial artery stenosis have a higher risk of recurrent ischemic stroke.^21–23^ Moreover, treatment with antiplatelet agents is supported by strong evidence for secondary prevention in these patients.^21,24–26^ Accordingly, in the CVS (+) stratum, the addition of antiplatelet therapy might have been expected to provide an incremental benefit for secondary stroke prevention. However, no significant difference in stroke recurrence was observed between the treatment groups in this study. Several observational studies from East Asian countries have similarly reported no superiority of combination therapy over OAC monotherapy in patients with NVAF and extracranial or intracranial artery stenosis.^27–29^ Unlike these studies, the present analysis was based on a randomized trial and may therefore be less susceptible to confounding by indication. Our findings are also consistent with randomized and observational data in other vascular beds, including coronary and systemic atherosclerosis, as discussed in the main trial.^15^ Notably, the 2-year incidence of recurrent ischemic stroke in the OAC monotherapy group was similar between the CVS (+) and CVS (−) strata (13.0% vs. 13.1%), suggesting that, among patients receiving OAC, the presence of CVS was not associated with a markedly higher recurrence risk in this cohort. A potential explanation, based on ex vivo data, is that OACs may already exert a partial antiplatelet effect through inhibition of thrombin-mediated platelet activation, thereby limiting any additional benefit from the concurrent use of antiplatelet agents.^30^

In the present study, the excess bleeding with combination therapy was not accompanied by a significant difference in intracranial hemorrhage between the treatment groups. Consistent with our findings, a propensity score-matched study of patients with atrial fibrillation and acute ischemic stroke, a clinically distinct population, showed that combination therapy increased gastrointestinal bleeding at all time-points, whereas the increase in intracranial hemorrhage became significant only beyond 12 months.^31^ In the main ATIS-NVAF trial, gastrointestinal bleeding was the most common hemorrhagic adverse event,^15^ suggesting that the excess bleeding with combination therapy may have been largely extracranial; however, bleeding sites were not compared between strata in the present analysis.

To the best of our knowledge, this is the first detailed analysis from a randomized trial to specifically examine the impact of CVS on the efficacy and safety of antithrombotic therapy for secondary stroke prevention in patients with NVAF. Although vascular disease is an established independent predictor of ischemic stroke in patients with NVAF, previous studies have focused primarily on coronary and peripheral artery diseases, and evidence regarding cerebrovascular stenosis, particularly intracranial artery stenosis, from randomized trials has been limited. Furthermore, because both the subgroup variable (CVS status) and the outcomes were prespecified in the statistical analysis plan of the main trial, this analysis is less susceptible to the risk of spurious findings inherent in post hoc subgroup analyses.

This study had some limitations that warrant consideration. First, this analysis was a prespecified subgroup analysis of an open-label randomized trial that was terminated early for futility, and the number of events within each stratum was limited. In particular, intracranial hemorrhage events were too few to allow reliable comparisons, and a clinically relevant increase in intracranial hemorrhage with combination therapy cannot be excluded. In addition, the trial was not powered for subgroup comparisons, and no adjustment was made for multiple comparisons; therefore, the findings should be interpreted with caution. Second, information regarding the severity of stenosis and plaque vulnerability, such as plaque imaging, was unavailable. Because vulnerable plaques are a strong risk factor for atherothrombotic recurrence, OAC monotherapy may not be sufficient in patients with unstable or symptomatic plaques, in whom antiplatelet therapy may play a more essential role. However, whether the present findings extend to such patients remains to be determined. Third, adjustment for baseline differences between treatment groups may have been incomplete. Although the analyses were adjusted for the CHADS2 score and sex, the location of stenosis (intracranial vs. carotid) and the prevalence of ischemic heart disease in the CVS (+) stratum differed between treatment groups by chance and were not accounted for in the model. Fourth, the CVS (−) stratum comprised a heterogeneous population with other forms of ASCVD, such as ischemic heart disease and atherothrombotic or lacunar stroke, and therefore did not represent patients without atherosclerosis. Moreover, whether recurrent ischemic strokes occurred in the vascular territory of the stenotic artery was not assessed. Finally, this trial exclusively included patients in Japan, and the steering committee consisted of investigators from Japanese institutions, without specific measures to ensure its diversity; therefore, the generalizability of our findings to other populations may be limited. Larger prospective studies are warranted to confirm our findings, particularly those regarding the optimal antithrombotic strategy for patients with NVAF and concurrent CVS.

## Conclusions

In this prespecified subgroup analysis of the ATIS-NVAF trial, cerebrovascular stenosis did not significantly modify the effect of combination therapy on recurrent ischemic stroke or bleeding. In patients with cerebrovascular stenosis, adding antiplatelet therapy to OAC was not associated with a reduction in recurrent ischemic stroke but was associated with a higher risk of bleeding. These findings do not support the routine addition of antiplatelet therapy to OAC on the basis of cerebrovascular stenosis alone.

## Funding

This study was partially supported by the Japan Thrombosis Investigator-Initiated Research Program funded by Bristol Myers Squibb and Pfizer. The funders had no role in the design and conduct of the study; the collection, management, analysis, and interpretation of the data; the preparation, review, or approval of the manuscript; or the decision to submit the manuscript for publication.

## Acknowledgements

We thank the ATIS-NVAF Trial Investigators for conducting the original trial and making this subgroup analysis possible.

## Disclosures

Dr. Shirakawa reports lecture fees from Johnson & Johnson, Stryker, Kaneka, Asahi Intecc, Japan Lifeline, and Medtronic. Dr. Uchida reports lecture fees from Daiichi Sankyo, Stryker, Kaneka, Tokai Medical, Asahi Intecc, and Medtronic. Dr. Yazawa reports lecture fees from Daiichi Sankyo, Otsuka Pharmaceutical, Stryker Japan, Century Medical, Japan Lifeline, Kaneka, Johnson & Johnson MedTech, Asahi Intecc J-Sales, Terumo, and Abbott Medical Japan. Dr. Koga reports research funding from Boston Scientific and Daiichi Sankyo, all outside the submitted work. Dr. Yoshimoto reports personal fees from Eli Lilly, Daiichi Sankyo, Medicos Hirata, Nippon Boehringer Ingelheim, Stryker, Takeda Pharmaceutical, and Tonbridge Medical. Dr. Hirano reports lecture fees from Bayer Yakuhin and Daiichi Sankyo. Dr. Toyoda reports a grant from SoftBank Group; speaker fees from Daiichi Sankyo; and served as a consultant for Janssen. Dr. Sakai reports research grants from B. Braun Aesculap, Century Medical, Japan Lifeline, Kaneka, Medtronic, N.B. Medical, Penumbra, Stryker, Terumo, T.G. Medical, and Toro Neurovascular; lecture fees from B. Braun Aesculap, Kaneka, Medtronic, Medikit, SB Kawasumi, Stryker, and Terumo; and membership on advisory boards for Johnson & Johnson MedTech, Medtronic, and Terumo outside the submitted work. Dr. Yoshimura reports lecture fees from Stryker Japan, Medtronic Japan, Johnson & Johnson, Terumo, Kaneka Medics, Daiichi Sankyo, Nxera Pharma, Eisai, and Bristol Myers Squibb. Dr. Yamagami reports grants from Bristol Myers Squibb during the conduct of the study; lecture fees from Daiichi Sankyo, Otsuka Pharmaceutical, Stryker Japan, Boston Scientific Japan, and Abbott Medical Japan outside the submitted work; and holds an endowed department funded by JA Ibaraki. The other authors report no conflicts.

## Non-standard Abbreviations and Acronyms

ASCVD: atherosclerotic cardiovascular disease
ATIS-NVAF: antithrombotic therapy in ischemic stroke patients with nonvalvular atrial fibrillation and atherothrombosis
CI: confidence interval
CVS: cerebrovascular stenosis
HR: hazard ratio
IQR: interquartile range
NVAF: nonvalvular atrial fibrillation
OAC: oral anticoagulant

## Notes

### Clinical Trial

clinicaltrials.gov: NCT03062319

### Author Declarations

Institutional Review Board of Hyogo Medical University (approval number: 5215)

## References

1. Granger CB, Alexander JH, McMurray JJV, Lopes RD, Hylek EM, Hanna M, Al-Khalidi HR, Ansell J, Atar D, Avezum A, et al. Apixaban versus Warfarin in Patients with Atrial Fibrillation. N Engl J Med. 2011;365:981–992. doi: 10.1056/NEJMoa1107039

2. Nakamura A, Kuroda J, Ago T, Hata J, Matsuo R, Arakawa S, Kuwashiro T, Yasaka M, Okada Y, Kitazono T, et al. Causes of Ischemic Stroke in Patients with Non-Valvular Atrial Fibrillation. Cerebrovasc Dis. 2016;42:196–204. doi: 10.1159/000445723

3. Connolly S, Pogue J, Hart R, Pfeffer M, Hohnloser S, Chrolavicius S, Pfeffer M, Hohnloser S, Yusuf S. Clopidogrel plus aspirin versus oral anticoagulation for atrial fibrillation in the Atrial fibrillation Clopidogrel Trial with Irbesartan for prevention of Vascular Events (ACTIVE W): a randomised controlled trial. Lancet. 2006;367:1903–1912. doi: 10.1016/s0140-6736(06)68845-4

4. Connolly SJ, Ezekowitz MD, Yusuf S, Eikelboom J, Oldgren J, Parekh A, Pogue J, Reilly PA, Themeles E, Varrone J, et al. Dabigatran versus Warfarin in Patients with Atrial Fibrillation. N Engl J Med. 2009;361:1139–1151. doi: 10.1056/NEJMoa0905561

5. Giugliano RP, Ruff CT, Braunwald E, Murphy SA, Wiviott SD, Halperin JL, Waldo AL, Ezekowitz MD, Weitz JI, Špinar J, et al. Edoxaban versus Warfarin in Patients with Atrial Fibrillation. N Engl J Med. 2013;369:2093–2104. doi: 10.1056/NEJMoa1310907

6. Patel MR, Mahaffey KW, Garg J, Pan G, Singer DE, Hacke W, Breithardt G, Halperin JL, Hankey GJ, Piccini JP, et al. Rivaroxaban versus Warfarin in Nonvalvular Atrial Fibrillation. N Engl J Med. 2011;365:883–891. doi: 10.1056/NEJMoa1009638

7. Mant J, Hobbs FDR, Fletcher K, Roalfe A, Fitzmaurice D, Lip GYH, Murray E. Warfarin versus aspirin for stroke prevention in an elderly community population with atrial fibrillation (the Birmingham Atrial Fibrillation Treatment of the Aged Study, BAFTA): a randomised controlled trial. Lancet. 2007;370:493–503. doi: 10.1016/S0140-6736(07)61233-1

8. Xue S, Na R, Dong J, Wei M, Kong Q, Wang Q, Qiu X, Li F, Song H. Characteristics and Mechanism of Acute Ischemic Stroke in NAVF Patients With Prior Oral Anticoagulant Therapy. Neurologist. 2023;28:379–385. doi: 10.1097/nrl.0000000000000504

9. Zietz A, Polymeris AA, Helfenstein F, Schaedelin S, Hert L, Wagner B, Seiffge DJ, Traenka C, Altersberger VL, Dittrich T, et al. The impact of competing stroke etiologies in patients with atrial fibrillation. Eur Stroke J. 2023;8:703–711. doi: 10.1177/23969873231185220

10. Kojima K, Fukamachi D, Okumura Y. Ischemic Stroke Patients with Non-Valvular Atrial Fibrillation have a Risk for Aortogenic Embolizations. J Atheroscler Thromb. 2021;28:786–788. doi: 10.5551/jat.62890

11. Dewilde WJM, Oirbans T, Verheugt FWA, Kelder JC, De Smet BJGL, Herrman J-P, Adriaenssens T, Vrolix M, Heestermans AACM, Vis MM, et al. Use of clopidogrel with or without aspirin in patients taking oral anticoagulant therapy and undergoing percutaneous coronary intervention: an open-label, randomised, controlled trial. Lancet. 2013;381:1107–1115. doi: 10.1016/S0140-6736(12)62177-1

12. Cannon CP, Bhatt DL, Oldgren J, Lip GYH, Ellis SG, Kimura T, Maeng M, Merkely B, Zeymer U, Gropper S, et al. Dual Antithrombotic Therapy with Dabigatran after PCI in Atrial Fibrillation. N Engl J Med. 2017;377:1513–1524. doi: 10.1056/NEJMoa1708454

13. Yasuda S, Kaikita K, Akao M, Ako J, Matoba T, Nakamura M, Miyauchi K, Hagiwara N, Kimura K, Hirayama A, et al. Antithrombotic Therapy for Atrial Fibrillation with Stable Coronary Disease. N Engl J Med. 2019;381:1103–1113. doi: 10.1056/NEJMoa1904143

14. Cho MS, Kang D-Y, Ahn J-M, Yun S-C, Oh Y-S, Lee CH, Choi E-K, Lee JH, Kwon CH, Park G-M, et al. Edoxaban Antithrombotic Therapy for Atrial Fibrillation and Stable Coronary Artery Disease. N Engl J Med. 2024;391:2075–2086. doi: 10.1056/NEJMoa2407362

15. Okazaki S, Tanaka K, Yazawa Y, Doijiri R, Koga M, Ihara M, Yamamoto S, Kamiyama K, Honda Y, Uchida K, et al. Optimal Antithrombotics for Ischemic Stroke and Concurrent Atrial Fibrillation and Atherosclerosis: A Randomized Clinical Trial. JAMA Neurol. 2025;82:1227–1234. doi: 10.1001/jamaneurol.2025.3662

16. Schulman S, Kearon C. Definition of major bleeding in clinical investigations of antihemostatic medicinal products in non-surgical patients. J Thromb Haemost. 2005;3:692–694. doi: 10.1111/j.1538-7836.2005.01204.x

17. Kaatz S, Ahmad D, Spyropoulos AC, Schulman S. Definition of clinically relevant non-major bleeding in studies of anticoagulants in atrial fibrillation and venous thromboembolic disease in non-surgical patients: communication from the SSC of the ISTH. J Thromb Haemost. 2015;13:2119–2126. doi: 10.1111/jth.13140

18. Kleindorfer DO, Towfighi A, Chaturvedi S, Cockroft KM, Gutierrez J, Lombardi-Hill D, Kamel H, Kernan WN, Kittner SJ, Leira EC, et al. 2021 Guideline for the Prevention of Stroke in Patients With Stroke and Transient Ischemic Attack: A Guideline From the American Heart Association/American Stroke Association. Stroke. 2021;52:e364–e467. doi: 10.1161/STR.0000000000000375

19. Miyamoto S, Ogasawara K, Kuroda S, Itabashi R, Toyoda K, Itoh Y, Iguchi Y, Shiokawa Y, Takagi Y, Ohtsuki T, et al. Japan Stroke Society Guideline 2021 for the Treatment of Stroke. Int J Stroke. 2022;17:1039–1049. doi: 10.1177/17474930221090347

20. Gage BF, Waterman AD, Shannon W, Boechler M, Rich MW, Radford MJ. Validation of Clinical Classification Schemes for Predicting Stroke: Results From the National Registry of Atrial Fibrillation. JAMA. 2001;285:2864–2870. doi: 10.1001/jama.285.22.2864

21. Chimowitz MI, Lynn MJ, Howlett-Smith H, Stern BJ, Hertzberg VS, Frankel MR, Levine SR, Chaturvedi S, Kasner SE, Benesch CG, et al. Comparison of Warfarin and Aspirin for Symptomatic Intracranial Arterial Stenosis. N Engl J Med. 2005;352:1305–1316. doi: 10.1056/NEJMoa043033

22. Hurford R, Sekhar A, Hughes TAT, Muir KW. Diagnosis and management of acute ischaemic stroke. Pract Neurol. 2020;20:304–316. doi: 10.1136/practneurol-2020-002557

23. Lehtola H, Airaksinen KEJ, Hartikainen P, Hartikainen JEK, Palomäki A, Nuotio I, Ylitalo A, Kiviniemi T, Mustonen P. Stroke recurrence in patients with atrial fibrillation: concomitant carotid artery stenosis doubles the risk. Eur J Neurol. 2017;24:719–725. doi: 10.1111/ene.13280

24. Chimowitz MI, Lynn MJ, Derdeyn CP, Turan TN, Fiorella D, Lane BF, Janis LS, Lutsep HL, Barnwell SL, Waters MF, et al. Stenting versus Aggressive Medical Therapy for Intracranial Arterial Stenosis. N Engl J Med. 2011;365:993–1003. doi: 10.1056/NEJMoa1105335

25. Messas E, Goudot G, Halliday A, Sitruk J, Mirault T, Khider L, Saldmann F, Mazzolai L, Aboyans V. Management of carotid stenosis for primary and secondary prevention of stroke: state-of-the-art 2020: a critical review. Eur Heart J Suppl. 2020;22:M35–M42. doi: 10.1093/eurheartj/suaa162

26. Paciaroni M, Bogousslavsky J. Antithrombotic therapy in carotid artery stenosis: an update. Eur Neurol. 2015;73:51–56. doi: 10.1159/000367988

27. Tsai CT, Chan YH, Liao JN, Chen TJ, Lip GYH, Chen SA, Chao TF. The optimal antithrombotic strategy for post-stroke patients with atrial fibrillation and extracranial artery stenosis-a nationwide cohort study. BMC Med. 2024;22:113. doi: 10.1186/s12916-024-03338-7

28. Heo J, Lee H, Lee IH, Lim IH, Hong SH, Shin J, Nam HS, Kim YD. Combined use of anticoagulant and antiplatelet on outcome after stroke in patients with nonvalvular atrial fibrillation and systemic atherosclerosis. Sci Rep. 2024;14:304. doi: 10.1038/s41598-023-51013-3

29. Chen J, Cheng J, Ye Q, Liu Y, Zhang Y, Zhang Z. Antithrombotic agents and effect on outcomes in ischemic stroke with atrial fibrillation and large artery atherosclerosis: a real-world study. Front Neurol. 2025;16:1576250. doi: 10.3389/fneur.2025.1576250

30. Renda G, Bucciarelli V, Barbieri G, Lanuti P, Berteotti M, Malatesta G, Cesari F, Salvatore T, Giusti B, Gori AM, et al. Ex Vivo Antiplatelet Effects of Oral Anticoagulants. J Cardiovasc Dev Dis. 2024;11:111. 10.3390/jcdd11040111

31. Farrokh S, Nalleballe K, Onteddu S, Suarez JI, Bösel J, Shah VA. Bleeding Risk With Combining Antiplatelets and Anticoagulants for Secondary Stroke Prevention: A Propensity Score–Matched Analysis. J Am Heart Assoc. 2025;14:e042767. doi: 10.1161/JAHA.125.042767

